# Nutritional Supplementation for Children Recovering from Long-Term Diarrhea in Kenya: A Mixed-Methods Study on Caregiver Acceptability and Adherence

**DOI:** 10.64898/2026.12.14.26370396

**Authors:** Cayenne Buell, Catherine Achieng, Emily Yoshioka, Maurine Okello, Mame M Diakhate, Joyce Otieno, Ruchi Tiwari, Kirkby D Tickell, Lucia Keter, Grace John-Stewart, Benson O Singa, Patricia B Pavlinac, Arianna Rubin Means

**Affiliations:** Department of Global Health, University of Washington, Seattle, WA, USA; Kenya Medical Research Institute (KEMRI), Nairobi, Kenya

## Abstract

This study assessed caregiver acceptability of and adherence to two breastmilk-derived supplements, lactoferrin and lysozyme, administered daily for 16 weeks to children recovering from diarrhea and wasting in Kenya. This explanatory sequential mixed-methods study was nested within a double-blind, randomized, placebo-controlled trial testing the supplements as a method to reduce diarrhea incidence and improve nutritional recovery. Eligible children were aged 6-24 months, had received medical care for diarrhea and were being discharged, had a mid-upper arm circumference of <12.5cm, and were not being exclusively breastfed. Caregivers of enrolled children and healthcare workers at the recruitment sites participated in focus group discussions. Caregivers met with the research team every two weeks to replenish IP supply, review pictorial adherence logs, and complete standardized surveys. Primary outcome measures were 1) acceptability of the IP, measured as the median response to a four-item, five-point Likert scale in surveys administered to caregivers every two weeks, and 2) adherence to the IP, measured as the number of sachets consumed per 14-day course, as verified by pictorial logs and returned sachet counts. A total of 600 caregiver-child dyads were included in this study. Adherence was high across all time points (median 14 sachets per two-week course; 91%–98% adherence). A one-unit increase in acceptability was associated with 34% higher odds of full adherence (OR: 1.34; 95% CI: 1.16 – 1.55; p<0.01). Qualitative findings revealed that family member support, home visits, and pictorial adherence logs facilitated adherence. Administration fatigue, community stigma surrounding supplementation, and food insecurity that resulted in supplement sharing were barriers to adherence. While caregiver adherence and acceptability of the IP were high, addressing challenges such as stigma, administration fatigue, and resource limitations may strengthen future implementation efforts and promote sustained use.

**Ethics Statement:** This study was approved by the institutional review boards of the Kenya Medical Research Institute, the University of Washington, the Kenyan Pharmacy and Poisons Board, and the Kenyan National Commission on Science, Technology and Innovation.

**Trial Registration Number:** NCT05519254, PACTR202108480098476

## BACKGROUND AND SIGNIFICANCE

Diarrhea is a leading cause of morbidity and mortality among children under five and results in nearly half a million deaths annually worldwide.^1^ The burden of pediatric diarrhea is high in low- and middle-income countries, where quality healthcare, clean water, and adequate sanitation are often limited and rates of malnutrition are high.^2–4^ Frequent episodes of diarrhea and prolonged duration can impair nutrient absorption and cause enteric dysfunction, leading to long-term complications such as growth failure and stunting.^5^ Current treatment and management strategies focus primarily on addressing immediate diarrhea sequelae, such as dehydration and micronutrient deficiencies, but do not address these long-term complications.^6^

To address the gap in safe interventions targeting the long-term effects of diarrhea, our team conducted a double-blind, randomized, placebo-controlled clinical trial evaluating the efficacy of two investigational products (IPs), lactoferrin and lysozyme supplementation, delivered over 16 weeks in reducing diarrhea incidence and improving nutritional recovery among affected children.

Lactoferrin and lysozyme are milk-derived products that target enteric bacteria and gut barrier function, have favorable safety profiles, and are easy to integrate into existing healthcare systems due to their stability at room temperature.^7–10^

Successful implementation and scale-up of interventions require an understanding of their acceptability and adherence among intended consumers. Interventions delivered over a long period of time pose a particular challenge due to fatigue, lack of trust, and the perception of adverse events from the intervention.^11,12^ Acceptability refers to “the perception among implementation stakeholders that a given treatment, service, practice, or innovation is agreeable, palatable, or satisfactory.”^13^ Adherence is defined as the “extent to which the patient’s behavior matches agreed recommendations from the prescriber.”^14^ Factors that influence patient adherence may include product packaging, sensory characteristics of the product, and ease of product administration.^15^ Acceptability and adherence are closely linked, as consumers are more likely to adhere to the administration of a product that they find acceptable.^16^ However, adherence is also influenced by a combination of individual beliefs and broader social and contextual factors.^17^

This study applies the Theoretical Domains Framework (TDF) to assess the acceptability of and adherence to lactoferrin and lysozyme supplementation among Kenyan caregivers with children recovering from diarrhea. Findings from this study may inform the design and delivery of future supplementation programs that rely on repeated caregiver administration over a long period of time, such as pediatric iron or micronutrient supplementation initiatives.^17^

## METHODS

### Study design

In the parent study, caregiver-child dyads were enrolled and followed for six months. Caregivers received daily sachets containing 41.5 grams of one of four formulations: lactoferrin with rice powder, lysozyme with rice powder, both lactoferrin and lysozyme, or placebo (rice powder only). Study counselors instructed the caregivers on how to mix the sachet with Uji, a locally consumed porridge made from dried maize or sorghum. Counselors monitored caregivers during the first attempt to ensure comprehension of administration. Caregivers administered the IP daily for 16 weeks, with one course of IP equating to a 14-day supply of individual-serving sachets. Community health workers made biweekly home visits on Weeks 2, 6, 8, 12, and 14 after enrollment. Caregiver-child dyads returned to clinics for follow-up visits on Weeks 4, 10, 16, with a study close-out visit at Week 24. The study flow is described in detail elsewhere.^18^ Study staff and caregivers were blinded to which intervention arm the enrolled children were assigned to.

This study is an explanatory sequential mixed-methods design (quan → QUAL) to assess caregiver acceptability of and adherence to the IP for young children recovering from diarrhea. Quantitative analysis preceded qualitative data collection and analysis. Greater analytic weight was given to the qualitative data to contextualize and explain quantitative findings. Integration of quantitative and qualitative data involved connecting the results from the initial quantitative phase to help sample for the follow-up qualitative data collection phase and triangulation to compare and contrast findings about acceptability and adherence across data collection streams.

### Study setting

This study took place in Homa Bay, Kisii, and Migori Counties in Western Kenya. These sites were selected due to their high prevalence of childhood diarrhea and malnutrition.^19–21^ Data were collected at county and sub-county hospitals.

### Study population

Children included in this study were aged 6-24 months, had received medical care for diarrhea and were ready for discharge from either inpatient or outpatient care, had a mid-upper arm circumference of <12.5cm at screening, and were not exclusively breastfeeding. Caregivers had to provide consent, remain in the study area for six months, and not be enrolled in another study. A total of 600 child-caregiver dyads were enrolled in this study.

### Participant recruitment

Participant recruitment began on March 10, 2023, and ended February 19, 2025. Participants included caregivers of children enrolled in the parent study. Study staff purposively selected participants for focus group discussions (FGDs). Caregivers with ≥85% adherence to the IP sachets over the 16 weeks of administration were invited to participate in a “high adherers” FGD group, and caregivers with <85% adherence across the study were invited to participate in a “low adherers” FGD group. Healthcare workers (HCWs) involved in pediatric or nutritional care at the participating clinics were invited to partake in FGDs after 50% of study participants (N=300) were enrolled.

### Ethics statement

The Kenya Medical Research Institute Scientific and Ethics Review Unit (Protocol No. 4274) and the Pharmacy and Poisons Board (Protocol No. ECCT/21/10/05) approved this study. The study team obtained written informed consent from the parent or legal guardian of each participating child prior to enrollment, using the caregiver’s preferred language. Additional written informed consent was conducted prior to qualitative data collection. For caregivers unable to read or write, trained study staff read the consent form aloud and documented consent using a fingerprint in the presence of an impartial witness independent of the study team.

### Theoretical framework

The TDF consolidates constructs from multiple behavioral theories into 14 domains: knowledge; skills; social/professional role and identity; beliefs about capabilities; optimism; beliefs about consequences; reinforcement; intentions; goals; memory, attention, and decision processes; environmental context and resources; social influences; emotion; and behavioral regulation.^22,23^ The TDF has been widely used in implementation research to identify behavioral determinants and guide intervention development.^24–26^ This framework is especially relevant for preventative interventions like the parent study, which may face greater adherence challenges if caregivers do not perceive an urgent need for the IP or immediate benefit from its use. The TDF informed the development of the semi-structured interview guide and qualitative codebook (Supplemental Materials 1 and 2, respectively) and provided a structure for categorizing relationships between caregiver behavior and intervention uptake.

### Data collection

Study staff collected quantitative data from caregivers during scheduled biweekly home visits (Weeks 2, 6, 8, 12, and 14). At each visit, study staff administered short standardized questionnaires on the administration, use and experience, and relevant health information. Caregivers also completed pictorial adherence logs to document daily administration, which the study staff used to assess adherence. Additional details on survey administration and data collection procedures are available in the parent study protocol.^18^

For the qualitative component, study staff conducted semi-structured FGDs informed by the TDF, with both caregivers and HCWs. Semi-structured interview guides were piloted and refined before use. The guides explored perceptions of diarrhea risk, malnutrition, and healthcare-seeking behavior; experiences administering the IP; and suggested changes to product delivery that could affect future acceptability and adherence. FGDs took place at hospitals during lunch or after work hours. All discussions were audio-recorded, transcribed (and translated when needed), and stored in a restricted-access shared folder. Following each interview, the facilitator completed a debrief report to record notable interactions and dynamics not otherwise captured in the recording. Participants received refreshments and 600 Kenyan shillings in compensation. Participant IDs were used to anonymize responses.

### Study outcomes

The primary outcomes of interest were IP acceptability and adherence.

Acceptability was measured as the percentage of caregivers who indicated that administering the IP was either desirable or satisfactory, based on their responses to a four-item, five-point Likert scale used in surveys conducted during follow-up visits every two weeks. Using psychometrically validated measures of acceptability, we took the median of the responses to each of the four items.^27^ FGDs provided qualitative insights into contextual factors influencing acceptability.

Adherence was measured by the number of IP sachets consumed, with higher counts indicating greater adherence. We considered two separate definitions for adherence: 1) self-reported adherence and 2) observed adherence. Self-reported adherence refers to the number of IP sachets consumed per course as reported by the caregivers via daily pictorial logs. Observed adherence refers to the number of returned empty IP sachets per course. Full adherence equates to the consumption of all 14 IP sachets per two-week course. For the analysis, we also created a binary adherence variable (adherent/non-adherent) where “fully adherent” is defined as 100% adherence (i.e., all sachets consumed per two-week course) and “not fully adherent” as anything less.

### Quantitative data analyses

To evaluate changes in acceptability across the full 16 weeks of IP administration, we used a mixed-effects Gaussian model with repeated measures using the mgcv package in R.^28^ To assess changes in adherence, we applied a Poisson regression model for the count data—once for self-reported adherence and once for observed adherence. Finally, we fit a logistic regression model to examine whether median caregiver acceptability of the IP was associated with binary adherence (fully adherent vs. not fully adherent), and included study week and its interaction with acceptability to assess whether this relationship changed over time. We treated acceptability as a continuous predictor and adherence as binary, with “fully adherent” being the consumption of all 14 sachets per study visit and “not fully adherent” being the consumption of less than 14 sachets per study visit. We used the lme4 package in R to run the logistic regression models.^29^

### Qualitative data analysis

Two coders analyzed the FGD transcripts, with a third team member serving as a tie-breaker where necessary. The team developed an initial codebook using a deductive approach informed by the TDF and interview guides, then iteratively expanded it with inductive codes that captured common or important responses that emerged from the transcripts.

To align on the coding approach, the coders first performed consensus coding on half of one transcript. Once the coding strategy was standardized, one coder completed primary coding of all transcripts while the secondary coder reviewed each transcript, validated the coding, and flagged any disagreements (adding, removing, or expanding codes) or areas that warranted further review. Analysis was conducted in Dedoose (Version 10.0.25).^30^ Both coders maintained analytic memos within Dedoose, as well as a shared spreadsheet to log any codes that required further discussion and/or a tiebreak.

## RESULTS

### Quantitative results

All 600 (100%) caregiver-child dyads who were enrolled in the parent trial were included in this study (Table 1). At enrollment, 314 (52%) of the children were aged 6-12 months, 198 (33%) were 13-18 months, and 88 (15%) were older than 18 months. The majority of children (550, 92%) were accompanied by their biological mothers. Other caregiver types included 30 (5%) grandmothers, 7 (1.2%) biological fathers, 7 (1.2%) aunts, 2 (0.3%) grandfathers, and 2 (0.3%) of “other” relation. Most children (584, 98%) had a history of breastfeeding. The median reported duration of diarrhea prior to enrollment was 7 days (IQR: 5, 9). Most children were HIV-unexposed (380, 63%), while 143 (24%) had an unknown HIV status. Median anthropometric measures included 12.15 cm mid-upper arm circumference, and Z-scores of -2.08 and -2.52 for length-for-age and weight-for-age, respectively.

**Table 1.** Characteristics of enrolled participants (N = 600).

|  | **N (%) or Median (IQR)** |
|---|---|
| **Child sex** |  |
| *Female* | 321 (54%) |
| *Male* | 279 (47%) |
| **Child age (months)** |  |
| *6-12* | 314 (52%) |
| *13-18* | 198 (33%) |
| *>18* | 88 (15%) |
| **Caregiver relationship to child** |  |
| *Biological mother* | 550 (92%) |
| *Biological father* | 7 (1.2%) |
| *Grandmother* | 30 (5%) |
| *Grandfather* | 2 (0.3%) |
| *Aunt* | 7 (1.2%) |
| *Other* | 2 (0.3%) |
| *Unknown* | 2 (0.3%) |
| **Child ever breastfed** |  |
| *Yes* | 584 (98%) |
| *Unknown* | 2 |
| **Days with diarrhea prior to enrollment** | 7 (5, 9) |
| **Child HIV status** |  |
| *Infected* | 6 (1.0%) |
| *Exposed-Uninfected* | 27 (4.5%) |
| *Exposed-Unknown* | 44 (7.3%) |
| *Unexposed* | 380 (63%) |
| *Unknown* | 143 (24%) |
| **Child upper arm circumference (cm)** | 12.25 (11.65, 12.35) |
| **Child length Z-score** | -2.08 (-3.10, -1.08) |
| **Child weight Z-score** | -2.52 (-3.39, -1.74) |

The IP’s acceptability increased slightly over the 16-week study period. A Gaussian linear regression model demonstrated a very small but significant increase in acceptability scores of 0.01-unit bi-weekly (p <0.0001). Median composite Likert scores remained consistent at 5.0, with the IQR narrowing from 4.5-5 in Week 2 to 5-5 by Week 6.

Adherence to the IP was also high across the 16-week study period. Median sachet consumption was consistently 14 per two weeks. A Poisson regression model indicated a nonsignificant 0.7% increase in adherence per subsequent study visit (p = 0.43). Self-reported adherence was lower than observed adherence at all weeks except Week 16, when it exceeded observed adherence (95% vs. 91%, respectively) (Table 2).

**Table 2.** Adherence as a binary outcome (fully adherent vs. not fully adherent) by study visit week.

|  | **Observed** |  | **Self-reported** |  |
| **Study visit week** | Adherent* | Non-adherent | Adherent | Non-adherent |
|---|---|---|---|---|
| Week 2 | 553 (94%) | 35 (6%) | 542 (92%) | 50 (8%) |
| Week 4 | 558 (96%) | 24 (4%) | 544 (94%) | 36 (6%) |
| Week 6 | 562 (96%) | 22 (4%) | 555 (95%) | 30 (5%) |
| Week 8 | 555 (96%) | 24 (4%) | 553 (96%) | 26 (4%) |
| Week 10 | 548 (96%) | 23 (4%) | 544 (95%) | 26 (5%) |
| Week 12 | 553 (97%) | 15 (3%) | 546 (96%) | 22 (4%) |
| Week 14 | 531 (98%) | 12 (2%) | 523 (97%) | 18 (3%) |
| Week 16 | 472 (91%) | 47 (9%) | 487 (95%) | 28 (5%) |

*\*Adherent = ≥14 IP sachets consumed per two weeks; non-adherent = <14 IP sachets consumed per two weeks.*

The results from the logistic regression model demonstrated that a one-unit increase in caregiver acceptability was associated with a 34% increase in the odds of full adherence (OR: 1.34; 95% CI: 1.16–1.55) (p-value = <0.01) (Table 3). Study week was not significantly associated with lower odds of adherence (OR: 0.93; 95% CI: 0.79–1.1; p = 0.38). The interaction between acceptability and study week was not significant (OR: 1.01; 95% CI: 0.88–1.1; p = 0.9), indicating that the relationship between acceptability and adherence did not meaningfully change over time.

**Table 3.** Logistic regression analysis of the relationship between caregiver acceptability and full adherence to the IP over the study duration.

| Predictor | Odds ratio | p-value | 95% CI |
|---|---|---|---|
| Caregiver acceptability | 1.34 | <0.01 | 1.16 – 1.5 |
| Time (Week) | 0.93 | .38 | 0.79 – 1.1 |

*CI = confidence interval*

### Qualitative Results

Seven FGDs were conducted—four with HCWs and three with caregivers. A total of 36 HCWs and 20 caregivers participated, with group sizes ranging from 6 to 10 individuals and averaging 1 hour and 59 minutes in duration. Due to high adherence among enrolled participants, the study team was only able to organize one FGD with caregivers classified as “low adherers.” Seven major themes pertaining to the acceptability of and adherence to the IP emerged during qualitative data analysis. Themes spanned TDF domains, with the domain of environmental context and resources emerging as a particularly dominant theme.

Theme #1: Caregivers’ emotional investment in their child’s well-being is a driving force behind the acceptability of the IP.

Caregivers demonstrated a deep sense of responsibility for their children’s health. This sense of responsibility often translated into high acceptability of the IP, even when caregivers had initial doubts or concerns. This theme emerged from a number of constructs and TDF domains: caregiver fears, motivating factors (Environmental context and resources), information seeking behaviors (Knowledge), and trust (Social influences).

> *“You have to be concerned because, you know, that’s one of your hands. If your hand is hurt, you have to be in pain. Now when he has a problem, just know that the problem is touching on you. You have to take the responsibility to ensure he gets well.”* – LowAdherers_N4_Site 4

Trust in the healthcare system also played a role in caregivers’ willingness to accept and administer the IP. While some caregivers expressed initial skepticism about the supplement, they often chose to move forward based on trust in HCWs and the research team administering it.

> *“I had a lot of worries if the medicine is ok but I had to trust the KEMRI people because they are doctors, so they know what is right for the baby… After 2-3 days my baby started eating, and he was improving.”* – HighAdherers_N2_Site 3

Theme #2: Food insecurity, resource constraints, and associated social pressures impact supplement use and adherence.

HCWs expressed concern that in food-insecure households, the IP was sometimes shared, diluted, or sold, thus reducing the intended child’s intake. This theme emerged from the constructs of food insecurity, competing priorities, and porridge preparation (Environmental context and resources); child experience (Emotion); and social influences (Social influences). These concerns were not confirmed by caregivers in the study, though they acknowledged the ethical dilemma of keeping the IP exclusively for one child despite social pressure to share.

> *“There is one neighbor who, when she saw me giving the baby drugs, would ask if I could give her some, but I told her this is only for this baby…If you want, go to the hospital and see if you can be enrolled…But on measuring, the baby did not qualify…So, I told her, you see, if I had given you medicine that could interfere with your baby, you might start blaming me, saying I gave you drugs that are not good.”* – LowAdherers_N1_Site 4

HCWs also noted that hunger and food scarcity may paradoxically facilitate acceptability and adherence, as caregivers in food-insecure households might find the supplement more acceptable due to the lack of alternative food sources.

> *“For those people who are in low socio-economic areas where she is literally hungry, then they’ll take anything. It was very easy for them to feed those children because of the hunger.”* – HCW_ N8_Site 4

Theme #3: Training family members enables consistent supplement administration in the caregiver’s absence.

One challenge in adhering to the IP schedule was competing caregiver demands, which occasionally led to forgetting to administer the IP and/or relying on untrained or improperly trained family members to administer the IP. Extending training beyond the primary caregiver to other family members helped to mitigate this challenge for some caregivers. Ensuring that other family members (e.g., grandmothers, older children, spouses) were educated in supplement preparation and administration was important for maintaining adherence. This theme came from the constructs of competing priorities (Environmental context and resources), remembering/forgetting (Memory, attention, and decision processes), and family support (Reinforcement).

> *“That is why we were advocating within the family, so not only one person knows how to prepare [the supplement]. So that even if she goes away, she can instruct another person to give.”* – HCW_N4_Site 1

Theme #4: Although many caregivers desired to continue administering the IP beyond the study, the treatment duration was often perceived to be too long and may have a negative influence on acceptability and adherence.

Visible improvements in the child’s health reinforced confidence, trust, and acceptability of the IP. Some caregivers expressed interest in using the product again, beyond the scope of the study, if their child were to experience a relapse. This theme reflects constructs of beliefs about the IP benefits (Beliefs about consequences), desires for continuity (Emotion), and administration fatigue and evidence that the IP is/is not working (Environmental context and resources).

> *“What I saw in this drug was good. This baby was not eating and was very thin but since I started using this drug, she is now better, and I would like to continue giving it to my child since it makes the baby strong and improves appetite.”* – LowAdherers_N1_Site 4

However, HCWs reported that the 16-week study duration was challenging for some caregivers. Some caregivers perceived the IP as medication for an acute illness, leading them to question the necessity of continuing use once the child demonstrated signs of recovery. Comparisons with shorter diarrhea treatments such as ORS and zinc (typically given for only ten days) reinforced misconceptions about when supplementation should be discontinued.

> *“Even the adherence towards zinc and ORS, some of them immediately the child stops diarrhea. They don’t continue issuing zinc for the ten days. So this investigational product, there is need for sensitization so they understand the impact or the reason why it takes long during administration.”* – HCW_N9_Site 4

Theme #5: Associations of the IP packaging with HIV medication increase stigma, but healthcare workers can play an important role in reducing this stigma through counseling.

This theme came from the constructs and domains of HW support (Reinforcement) and stigma (Social influences). The packaging of the IP was occasionally associated with HIV treatment, contributing to stigma around the supplement. HCWs noted that stigma might increase overreporting of adherence, as caregivers may feel pressure to return empty sachets even if doses were not taken.

> *“If the child does not adhere to the intake of the IP due to stigmatization, it means that this child will not complete the full 16-week course of that IP. There will be days that they miss out, so at the end you won’t get the exact thing you’re looking for because of these skipped days due to different challenges, like stigma and the child being followed up by their in-laws who think the child is [HIV] positive. We can’t know if they were really administering.”* – HCW_N5_Site 2

This stigma, however, may be mitigated by HCWs, who are responsible for ensuring caregivers are given appropriate and adequate information about the IP to reduce the association of the IP’s packaging with that of HIV medications.

> *“That is why when we go home, most of us we are also trained HTS providers. We have to sit with them and we counsel them….We have to impart the knowledge to them and we need that family, we need that caregiver adhering to and thinking its normal, it really happens.”*– HCW_N4_Site 3

Theme #6: Adherence to the IP is impacted by the child’s ability to easily consume the supplement, which is influenced by comorbidities, food preferences, and administration setting.

Caregivers noted that when a child experienced comorbid illness, it often reduced their appetite and willingness to consume the IP, sometimes leading caregivers to administer the supplement forcibly. This theme is founded on the constructs of the administration setting and child comorbidities (Environmental context and resources) and child experience (Emotion).

> *“At first it was difficult for the baby but he [got] used to it. There was a point when he had [the] flu and that made the baby not take the medication again, but now he is being forced…. I would hold the baby tightly without letting him go till he finishes the medicine.”* – HighAdherers_N6_Site 2

HCWs added that children’s food preferences are shaped by what they are used to at home, and introducing a new food was challenging for some caregivers. In some cases, children resisted the porridge if they associated it with the hospital, further complicating at-home administration for some caregivers.

> *“The environment will make the children not to take the porridge for one, a child was in the ward… now you want to give the porridge inside hospital. So to them they will see the porridge like you want to give them maybe injection”* – HCW_N6_Site 1

Theme #7: Supportive trial activities, including effective caregiver training, home visits, and adherence tools (such as the adherence log and diarrhea card), played a key role in driving high adherence rates.

Baseline training gave caregivers confidence in adequately preparing the IP for their child, particularly when the information was repeated by HCWs. The contributing constructs of this theme are administration confidence (Beliefs about capabilities); remembering/forgetting (Memory, attention, and decision processes); and areas of improvement, helpful training elements, home visits, and training effectiveness (Knowledge).

> *“The first day of preparation I did not know but when the doctor came, he explained to me everything and trained me and on the third day I prepared it on my own it was exactly the way the doctor showed me. This made me confident in preparation exactly like for the doctor.”* – LowAdherers_N2_Site 4

However, both HCWs and caregivers noted that training sessions held immediately after enrollment were difficult to absorb due to general fatigue from the long clinic visits.

> *“I was trained on so many things it was only the way we were trained at the beginning I cannot remember now but we were trained well.”* – LowAdherers_N3_Site 4

Adherence logs and diarrhea diary cards served as helpful tools for monitoring administration comprehension and identifying where retraining was needed. Home visits by study staff at Weeks 2, 6, 8, 12, and 14 provided support and encouragement to participants, sustaining motivation and adherence.

> *“So the best way to do it is just to follow up, which is very important and to ensure that these caregiver has learned the skills and can do it perfectly and can give the IP. When you are motivated and you are encouraged, you’ll also feel good and maybe that caregiver will even train other caregivers who are not yet perfect in the skills.”* – HCW_N4_Site 1

### Mixed Methods Interpretation

Quantitative data indicated that acceptability of the IP was uniformly high across all visits, with Likert scores consistently at or near the maximum value. Qualitative data, however, revealed more nuance. Caregivers sometimes felt that the duration of the administration was too long and became fatigued, while others negatively associated the packaging with HIV treatments and were concerned about stigma. Some caregivers faced personal or contextual barriers that made administering the IP difficult. Despite these challenges, caregivers continued to administer the IP. Considering the merged findings, acceptability was driven not only by palatability or ease of use, but also by maternal identity and moral obligation.

The drop in Week 16 adherence observed in the quantitative results was clarified by some of the qualitative findings. The final week may have coincided with administration fatigue, confusion about treatment duration, or caregivers’ perception that the child had already recovered and no longer needed the IP. Some caregivers compared the IP to medications such as zinc or ORS, which are administered for shorter durations, leading to doubts about the necessity of continued use. Others struggled with the burden of preparation or felt less urgency as visible improvements in the child’s health reduced the perceived need for the IP.

The qualitative data also contextualize the association between acceptability and adherence observed in the quantitative findings. Caregivers’ emotional investment in their children’s health and their trust in healthcare workers contributed to high acceptability, which in turn motivated consistent administration of the IP even in the face of challenges. Family support and effective training reinforced caregivers’ confidence and ability to sustain adherence despite competing responsibilities. These findings suggest that adherence was not solely driven by perceptions of palatability or convenience, but by caregivers’ sense of moral duty, empowerment through training, and the presence of social and structural supports that sustained their engagement.

The quantitative and qualitative findings converge in demonstrating high levels of both acceptability and adherence, and the qualitative data provide important context and clarity to the quantitative findings. We did not observe any major divergence in findings—any divergence observed was from qualitative insights that were not measured in the quantitative data. A comparison of convergent and divergent findings is presented in Table 4.

**Table 4.** Joint display of quantitative, qualitative, and mixed methods findings.

| **Quantitative finding** | **Qualitative finding** | **Illustrative quotes** | **Mixed methods interpretation** | **Theoretical Domains** |
|---|---|---|---|---|
| Acceptability was high across all study visits, with an increase of 0.1 units per week (p <0.0001). | Acceptability was largely driven by caregivers’ sense of maternal responsibility for the child’s well-being. (Theme 1) | “Y*ou have to be concerned because you know that’s one of your hands. …If your hand is hurt you have to be in pain. Now when he has a problem just know that, the problem is touching on you…you have to take the responsibility to ensure he gets well.”* –LowAdherers_N4_Site 4 | Quantitative and qualitative results converge. Caregivers accepted the IP because it aligned with parental goals of keeping children healthy. | Environmental context and resources, Knowledge, Trust |
|  | Associations of the IP packaging with HIV medication led to stigma and concerns about social perception. (Theme 5) | *“The notion of porridge given to HIV patients will affect the administration at home because the caregivers will feel that a neighbor also will think that this our child is HIV positive due to the fact that normally when the other flour came it was only given to people with HIV positive.* – HCW_N3_Site 1 | Results neither converge nor diverge. Quantitative results did not indicate that stigma affected adherence levels, but qualitative findings revealed social concerns about the IP’s appearance and packaging that could influence caregivers’ comfort using it. | Reinforcement, Social influences |
| Adherence–both observed and self-reported–was consistently high, with a median of 14 sachets consumed every two weeks (IQR 14,14). | Food insecurity and financial constraints made it challenging for caregivers to avoid splitting the IP amongst children; however, hungry children were more willing to consume the IP. (Theme 2) | *“There is no way the mama can use the two spoons to prepare porridge for baby A while baby B was there. So some, they use the whole flour.”* – HCW_N6_Site 2<br>*“For those people who are in low socio-economic areas where she is literally hungry, then they'll take anything. It was very easy for them to feed those children because of the hunger.”* – HCW_ N8_Site 4 | Findings both converge and diverge. Hunger drove high adherence, while suspected sharing did not align with the quantitative results of high adherence. Sharing was only noted by HCWs and not confirmed by caregivers. | Environmental context and resources, Emotion, Social influences |
|  | Extending training to family members enabled consistent adherence. (Theme 3) | *“I used to get support from my mother. She could prepare for me when [I] am in school and administer.”* – HighAdherers_N2_Site 1 | Quantitative and qualitative results converge. Familial support helped sustain high adherence despite competing demands and may explain subtle variation across caregivers. | Environmental context and resources; Memory, attention, and decision processes; Reinforcement |
|  | Child comorbidities, food preferences, and administration setting impacted adherence, serving as either barriers or facilitators. (Theme 6) | *“… a child was in the ward…now you want to give the porridge inside hospital. So to them they will see the porridge like you want to give them maybe injection”* – HCW_N6_Site 1 | Results diverge. Food preference challenges were not reflected in the high adherence rates observed in the quantitative data. | Environmental context and resources, Emotion |
|  | Training, home visits, and adherence logs and diaries supported caregiver self-sufficiency. (Theme 7) | *“The first day of preparation I did not know but when the doctor came, he explained to me everything and trained me …”* – LowAdherers_N2_Site 4 | Quantitative and qualitative results converge. These activities built caregiver confidence, which contributed to high adherence rates. | Beliefs about capabilities; Memory, attention, and decision processes; Knowledge |
| Study week was not significantly associated with lower odds of adherence (OR: .93; 95% CI: 0.79–1.1; p < 0.38), indicating stability over time. | Some caregivers desired continued IP use, while others viewed the 16-week duration as too long. (Theme 4) | *“I did not desire to stop, I desired to continue using it.”* – HighAdherers_N3_Site 1<br>*“…Four months was such a long time to be given a child medication every day. So some people felt that the treatment was taking too long.”* – HCW_N8_Site 4 | Results diverge. Qualitative insights suggest treatment duration may influence adherence more than quantitative data indicate. | Beliefs about consequences, Emotion, Environmental context and resources |

## DISCUSSION

In this explanatory sequential mixed methods study, the quantitative and qualitative data largely converged to indicate that the IP was acceptable to caregivers, that high adherence was feasible, and that key barriers to adherence included resource limitations and constraints, information overload, stigma, and changing perceptions of need over time. The TDF guided the interpretation of findings, highlighting a combination of influential domains, with a particular emphasis on environmental context and resources.

Caregivers and HCWs described challenges such as food insecurity, competing household and work responsibilities, and logistical demands of administering the IP at home. In food-insecure households, HCWs suspected that some caregivers diluted, shared, or sold the IP to others, which, if true, may indicate bias in quantitative adherence measurements. At the same time, scarcity sometimes increased the perceived value of the IP, as caregivers in households with limited food options viewed the supplement as an important nutritional resource. These findings counter other findings that demonstrate food insecurity as a barrier to medication adherence.^31,32^

Beyond contextual and resource constraints, training and knowledge about the administration of the IP also shaped caregiver adherence. Effective training and ongoing reinforcement through home visits instilled confidence in caregivers in preparing and administering the IP. At the same time, some caregivers reported feeling overwhelmed by the volume of information provided during the initial visit. Home visits played a dual role by reinforcing caregivers’ knowledge of how to prepare and administer the IP and by providing motivational support, which are key influences on behavior identified in the TDF. Caregivers described the visits as touchpoints for re-motivation, clarification, and support. This is consistent with evidence from Mascarenas et al., who found that community health worker home visits improved caregiver recognition and management of neonatal illness in rural Kenya.^33^ In urban India, home visits were shown to improve early childhood outcomes by strengthening caregiver knowledge and practice.^34^ A multi-country study also determined that home visits offer positive benefits in implementation efforts, but must be contextually feasible to implement at scale.^35^ In this study, caregivers and HCWs considered home visits a vital component of the intervention. However, assessing the feasibility of sustaining such visits at scale will require careful consideration of logistical constraints and human resource demands. Finally, we found evidence to suggest that extending training to other family members, beyond simply the primary caregiver, could further reinforce adherence. Supplementation programs might consider formal ways of engaging family members to increase the likelihood of adherence.

Emotional and identity-related motivators also played a role in sustaining adherence, even in the face of challenges. Caregivers described their children as an extension of themselves and perceived providing a beneficial supplement as morally and socially non-negotiable. Even when the IP was initially met with hesitation, this sense of emotional responsibility took precedence driving caregivers to administer the IP despite any concerns. Caregivers were further motivated to continue administering the IP when they observed tangible improvements in their child’s health, such as increased weight or improved appetite, reinforcing their belief about the IP’s effectiveness. Similar patterns have been observed in other studies, where visual improvements in a child’s health fueled motivation.^36^ However, these perceived improvements may also contribute to adherence decline towards the administration period’s end, as caregivers felt the treatment was no longer necessary. This contrasts with studies of interventions such as insecticide-treated bed nets in Tanzania, where adherence remained high despite declining incidence of malaria, suggesting that some health behaviors are easier to maintain even when perceived risk changes.^37^

Further, social perceptions and stigma influenced how caregivers navigated treatment. A few HCWs and caregivers commented on the resemblance between the IP packaging and that of antiretroviral medications, prompting concerns of community gossip and assumptions that their child had HIV. While for most caregivers this did not change their behaviors, a few described how stigma complicated administration or influenced how openly they could discuss the supplement at home. Culturally sensitive and effective packaging has been shown to play a key part in supplement uptake, as demonstrated by Kodish et al., who found that unappealing packaging and associations with illness limited uptake of micronutrient powders among refugee populations in Kenya.^38^ These results suggest that seemingly minor elements, such as product design and visual cues, have important social implications and require community input into future intervention design. Training HCWs to anticipate and proactively address stigma may help mitigate its effects and support more open dialogue about the IP.

## LIMITATIONS

A primary limitation of this analysis is the underrepresentation of low-adhering caregivers. Due to high overall adherence, only one FGD was conducted with this subgroup. Additionally, four of the seven FGDs were conducted with HCWs, which may have introduced an imbalance in the perspectives reflected in the final themes. We made efforts to minimize this bias by emphasizing caregiver sentiments and avoiding overinterpretation of HCW commentary about caregivers.

Second, adherence was measured using self-reports and counts of returned empty sachets, each of which are susceptible to misreporting. As HCWs noted in the FGDs, it is possible that some caregivers may have returned empty sachets that were not administered, raising concerns about the reliability of these measures.

## CONCLUSION

Caregiver adherence to and acceptability of the IP were consistently high in this clinical trial setting. This study demonstrates the value of pairing quantitative adherence measures with qualitative data to understand and explain caregiver behaviors and perceptions. Findings suggest that even when adherence is strong, caregivers face contextual challenges—such as stigma, information overload, and food insecurity—that can undermine long-term use. Reinforcement through home visits, trusted HCWs, and simplified guidance tools played a critical role in sustaining adherence.

## Data Availability

De-identified qualitative transcripts will be made available upon reasonable request to the corresponding author. Quantitative data will be made available when results from the parent study are published.

## STRENGTHS AND LIMITATIONS OF THIS STUDY

- Mixed-methods explanatory sequential study that leveraged the perspectives of participating caregivers and healthcare workers.
- Multiple adherence measures (self-reported and IP sachet counts) provided a more comprehensive assessment than reliance on a single measure.
- Limited representation of low-adhering caregivers in the qualitative data may have introduced selection bias favoring more adherent participants.
- Sampling healthcare workers during qualitative data collection, in addition to caregivers, may have yielded themes that are not fully representative of caregiver experiences, as they also account for external perspectives of caregiver behaviors.

## AUTHOR CONTRIBUTIONS

ARM, BS, and PP designed the methodology for this trial sub-study. ARM, EY, and CA developed qualitative data collection tools and piloted them. CB developed data analysis plans, cleaned and analyzed the quantitative data, led the qualitative analysis, and drafted the manuscript. CA facilitated qualitative data collection, served as a secondary coder for the qualitative analysis, and reviewed qualitative themes. ARM provided oversight and guidance on all analyses and served as a tie-breaker for qualitative coding discrepancies. PP and GJS provided input on data interpretation and study context. EY, MO, MMD, JO, RT, LK, KT, and BS contributed to data collection and verified quantitative results. All authors reviewed and approved the final manuscript.

